# Integrated Systemic Inflammatory, Oxidative Stress, Lipid, Renal and Hepatic Biomarker Alterations in Nigerian Patients with Primary Lung Cancer: A Pilot Case-Control Study

**DOI:** 10.64898/2026.12.13.26370374

**Authors:** Blessing Erinwusi, Omowumi Kayode, Abiodun Egwuenu, Evaristus Oboh, Samson Adeniran, Caleb Egwuenu, Kolapo Oyebola

## Abstract

**Background:** Lung Cancer (LC) is associated with profound systemic biochemical disturbances involving inflammation, oxidative stress, metabolic reprogramming, and organ dysfunction. Despite increasing LC incidence in Sub-Saharan Africa, comprehensive evaluations of these interconnected biochemical alterations remain limited. This study investigated inflammatory, oxidative stress, lipid, renal, and hepatic biomarkers in Nigerian patients with primary LC.

**Methods:** A pilot case-control study was conducted involving seven histologically confirmed patients with primary LC and seven non-cancer controls. Plasma concentrations of C-reactive protein (CRP), interleukin (IL)-6, IL-8, tumour necrosis factor-alpha (TNF-*α*), malondialdehyde (MDA), superoxide dismutase (SOD), catalase, lipid profile, renal function indices, and liver function parameters were determined using ELISA and standard enzymatic colourimetric assays. Data were analysed using the Mann-Whitney U test.

**Results:** Compared with controls, LC patients exhibited higher plasma inflammatory markers. Oxidative stress was evident by elevated MDA and reduced SOD and catalase. LC patients also demonstrated higher triglyceride concentrations but lower total cholesterol, HDL-cholesterol, and LDL-cholesterol. Renal impairment was reflected by increased urea and creatinine, accompanied by reduced sodium, potassium, chloride, and bicarbonate concentrations. Liver dysfunction was shown by elevated ALT, AST, and ALP activities with reduced bilirubin levels.

**Conclusion:** Primary LC in this Nigerian cohort was characterised by coordinated inflammatory activation, oxidative stress, dyslipidaemia, renal dysfunction, and hepatic injury, suggesting a multi-system biochemical dysregulation. These findings highlight the potential value of integrated biomarker panels for improving disease characterisation and monitoring in resource-limited settings. Larger multicentre studies are required to validate the diagnostic and prognostic significance of these biomarkers.

**Simple Summary:** Lung cancer cases are rising in Sub-Saharan Africa, yet there is a major gap in understanding how this disease affects the overall body chemistry in African patients. This study investigated the systemic impact of lung cancer by simultaneously assessing multiple blood markers related to inflammation, tissue damage, and organ function in Nigerian patients. Though a pilot study, the findings revealed that lung cancer triggers multiple bodily imbalances, including abnormal inflammatory responses, tissue stress, and critical dysfunction in vital organs. This research impacts the wider medical community by showing that lung cancer is a multi-system disease rather than just a localized lung issue. These insights could help clinicians in low-resource regions develop better, more accessible blood tests to monitor patient health and improve treatment strategies.

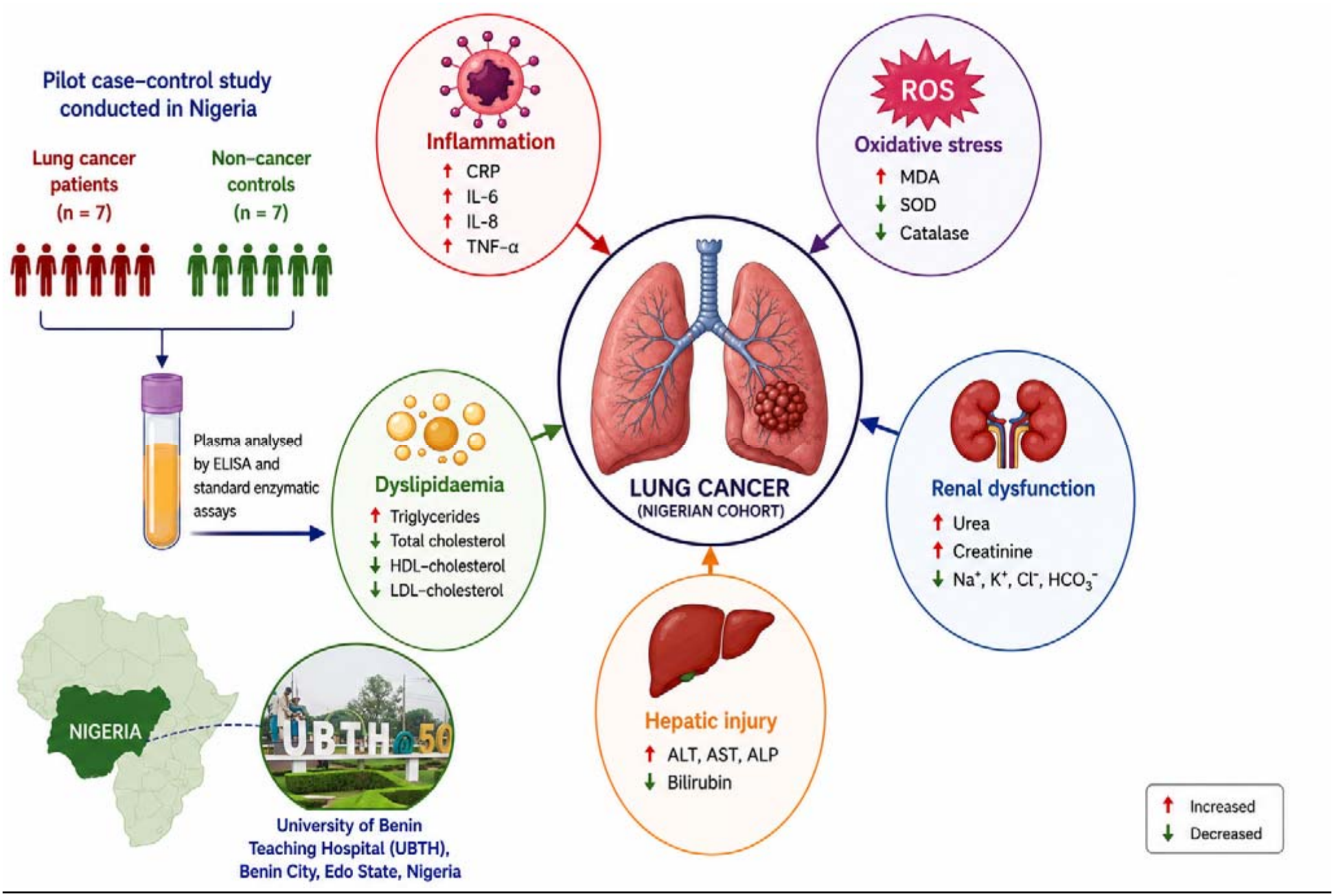

## 1. Introduction

Lung cancer remains the leading cause of cancer-related mortality worldwide, accounting for approximately 2.5 million new cases and over 1.8 million deaths annually, representing nearly one in five cancer deaths globally [1,2]. Despite remarkable advances in molecular diagnostics, targeted therapy, and immunotherapy, lung cancer continues to have poor overall survival because most patients present with advanced-stage disease [3,4]. Although the greatest burden has historically been reported in high-income countries, the incidence and mortality of lung cancer are increasing in many low- and middle-income countries, including those in Sub-Saharan Africa, where delayed diagnosis, inadequate screening programmes, and limited access to specialized oncology services contribute to poor outcomes [5,6]. In Nigeria, epidemiological and molecular data on lung cancer remain relatively limited, highlighting an urgent need for locally generated evidence to improve disease characterization and patient management [7–9].

Traditionally, lung cancer has been classified according to histopathological subtype and, more recently, by oncogenic driver mutations such as *EGFR, KRAS, ALK*, and *ROS1*, which have transformed therapeutic decision-making [3,4]. Increasing evidence indicates that lung cancer is a systemic disease characterized by chronic inflammation, oxidative stress, metabolic reprogramming, and progressive dysfunction of distant organs beyond the primary tumour site [10–12]. Through continuous interaction with immune cells and the tumour microenvironment, malignant cells promote biological processes that facilitate angiogenesis, immune evasion, invasion, metastasis, and cancer-associated cachexia, all of which are reflected by measurable alterations in circulating biochemical biomarkers [10,13].

Persistent inflammation represents one of the hallmarks of cancer and plays a pivotal role throughout lung carcinogenesis. The tumour microenvironment contains activated macrophages, neutrophils, fibroblasts, endothelial cells, and lymphocytes that produce numerous cytokines capable of promoting tumour progression [10,13]. Among the most extensively investigated inflammatory mediators are interleukin-6 (IL-6), interleukin-8 (IL-8), tumour necrosis factor-alpha (TNF-*α*), and C-reactive protein (CRP). IL-6 activates the JAK/STAT3 signalling pathway, enhancing tumour proliferation, angiogenesis, and immune suppression, whereas IL-8 promotes tumour invasion, epithelial–mesenchymal transition, and metastatic dissemination [14,15]. TNF-*α* contributes to chronic inflammatory signalling through activation of *NF-κB*, while CRP, an acute-phase protein synthesised by the liver in response to IL-6 stimulation, serves as a sensitive marker of systemic inflammation [13]. Elevated circulating concentrations of these biomarkers have consistently been associated with advanced disease stage, treatment resistance, and poor prognosis in patients with lung cancer [16,17].

Oxidative stress constitutes another critical mechanism underlying lung carcinogenesis. Excessive production of reactive oxygen species (ROS) by tumour cells and activated inflammatory cells overwhelms endogenous antioxidant defence systems, resulting in oxidative damage to lipids, proteins, and nucleic acids [18]. Persistent oxidative stress promotes DNA mutations, genomic instability, and activation of oncogenic signalling pathways that support tumour initiation and progression. Malondialdehyde (MDA), a major product of lipid peroxidation, is widely recognised as a reliable indicator of oxidative damage, whereas superoxide dismutase (SOD) and catalase are major enzymatic antioxidant defence mechanisms that neutralise reactive oxygen species [19]. Studies have reported increased MDA concentrations and reduced SOD and catalase activities in patients with lung cancer, suggesting a profound imbalance between oxidant production and antioxidant capacity [20,21].

Metabolic reprogramming is another defining characteristic of malignant transformation. In addition to increased glucose utilization, rapidly proliferating tumour cells exhibit extensive alterations in lipid metabolism to meet the demands for membrane biosynthesis, energy production, and intracellular signalling [10,11]. Consequently, abnormalities in circulating lipid profiles, including reduced total cholesterol, high-density lipoprotein cholesterol (HDL-C), low-density lipoprotein cholesterol (LDL-C), and elevated triglycerides, have been described in several malignancies, including lung cancer [22,23]. These alterations may result from increased tumour lipid utilization, systemic inflammatory responses, altered hepatic lipid synthesis, and cancer-associated cachexia, suggesting that circulating lipid biomarkers may provide valuable insight into tumour-associated metabolic adaptation [24].

Beyond inflammatory and metabolic disturbances, lung cancer frequently affects the functional integrity of other organ systems. Renal dysfunction may arise from chronic inflammation, dehydration, electrolyte imbalance, paraneoplastic syndromes, tumour-associated metabolic disturbances, or treatment-related nephrotoxicity, leading to abnormalities in plasma urea, creatinine, sodium, potassium, chloride, and bicarbonate concentrations [25,26]. Likewise, hepatic dysfunction may result from systemic inflammation, altered hepatic metabolism, metastatic spread, or paraneoplastic liver injury, producing elevations in alanine aminotransferase (ALT), aspartate aminotransferase (AST), alkaline phosphatase (ALP), and disturbances in bilirubin metabolism [27,28]. Collectively, these biochemical abnormalities reflect the systemic nature of lung cancer and may provide clinically useful information regarding disease severity and physiological status.

Despite growing interest in circulating biomarkers, most studies evaluating inflammatory, oxidative stress, metabolic, renal, and hepatic alterations in lung cancer have been conducted in Europe, North America, and Asia [4,24]. Comparatively little evidence exists from Sub-Saharan Africa, despite important differences in genetic diversity, environmental exposures, healthcare infrastructure, and disease presentation that may influence biomarker profiles [5,29]. In Nigeria, studies simultaneously evaluating multiple biochemical pathways in patients with primary lung cancer are particularly scarce, leaving an important evidence gap regarding the systemic biochemical consequences of the disease.

Therefore, this pilot case-control study investigated a comprehensive panel of inflammatory, oxidative stress, lipid, renal, and hepatic biomarkers among Nigerian patients with histologically confirmed primary lung cancer. By simultaneously evaluating these interconnected physiological pathways, this study sought to characterise the systemic biochemical signature associated with lung cancer and provide preliminary evidence supporting the potential utility of integrated biomarker profiling for disease characterisation and clinical monitoring in resource-limited settings.

## 2. Materials and Methods

### 2.1 Study design

This pilot hospital-based case-control study investigated alterations in inflammatory, oxidative stress, lipid, renal, and hepatic biochemical biomarkers among patients with primary lung cancer compared with non-cancer controls.

### 2.2 Study site

The study was conducted at the University of Benin Teaching Hospital (UBTH), Benin City, Edo State, Nigeria, a major tertiary referral centre providing specialized oncology services for southern Nigeria.

### 2.3 Study participants

The study included seven histologically confirmed primary lung cancer patients recruited consecutively from the Oncology Clinic of UBTH between March 11 and March 21, 2024. The control group consisted of seven apparently healthy individuals whose archived plasma samples were obtained from the Nigerian Institute of Medical Research (NIMR) biobank, Lagos. These samples had been collected, processed, and stored under standardised biobanking conditions and were selected based on sample integrity and availability for biochemical analyses.

### 2.4 Eligibility criteria

Eligible cases were adults (≥18 years) with histologically confirmed primary lung cancer who provided written informed consent. Control samples were obtained from apparently healthy individuals without documented malignancy. Participants with secondary or recurrent malignancies, severe co-morbid conditions likely to affect biochemical parameters, inadequate plasma samples, or incomplete clinical records were excluded. Archived control samples showing haemolysis or evidence of poor storage quality were also excluded.

### 2.5 Blood collection and plasma preparation

Approximately 5-8 mL of peripheral venous blood was collected into PAXgene Blood ccfDNA tubes (PreAnalytiX, Switzerland). Plasma was prepared using a double-centrifugation protocol adapted from El Messaoudi et al. to minimise contamination by cellular genomic DNA [30]. Whole blood was first centrifuged at 1,900 × g for 15 min, after which the plasma layer was carefully transferred without disturbing the buffy coat. A second centrifugation was performed at 16,000 × g for 10 min to remove residual cellular debris. Plasma aliquots were stored at -80°C until analysis. Archived control plasma samples had been processed and stored under comparable conditions before biochemical analyses.

### 2.6 Biochemical analyses

All biochemical analyses were performed according to the manufacturers’ instructions using commercially available assay kits under standardized laboratory conditions.

#### 2.6.1 Inflammatory biomarkers

Plasma concentrations of C-reactive protein (CRP), interleukin-6 (IL-6), interleukin-8 (IL-8), and tumour necrosis factor-*α* (TNF-*α*) were quantified using commercially available sandwich enzyme-linked immunosorbent assay (ELISA) kits. Biomarker concentrations were determined from standard calibration curves.

#### 2.6.2 Oxidative stress biomarkers

Oxidative stress status was assessed by measuring plasma malondialdehyde (MDA), superoxide dismutase (SOD), and catalase (CAT). MDA was determined using the thiobarbituric acid reactive substances (TBARS) assay, whereas SOD and catalase activities were measured spectrophotometrically using established methods [31,32]. Total protein concentration was determined using the Biuret method [33].

#### 2.6.3 Lipid profile

Total cholesterol (TC), triglycerides (TG), high-density lipoprotein cholesterol (HDL-C), and low-density lipoprotein cholesterol (LDL-C) were determined using enzymatic colorimetric assay kits according to the manufacturers’ instructions [34,35].

#### 2.6.4 Kidney function

Renal function was assessed by measuring plasma urea, creatinine, sodium, potassium, chloride, and bicarbonate using standard enzymatic, colorimetric, and clinical chemistry methods [34].

#### 2.6.5 Liver function

Hepatic function was evaluated by measuring alanine aminotransferase (ALT), aspartate aminotransferase (AST), alkaline phosphatase (ALP), and total bilirubin using commercially available enzymatic colorimetric assay kits following previously established laboratory procedures [35].

### 2.7 Statistical analysis

Descriptive statistics were used to summarise the demographic, clinical, and biochemical characteristics of the study population. Continuous variables were expressed as mean ± standard deviation (SD), while median and interquartile range (IQR) were reported where appropriate. The normality of data distribution was assessed using the Shapiro-Wilk test. Owing to the small sample size and non-normal distribution of several variables, comparisons between lung cancer patients and controls were performed using the Mann-Whitney U test. All statistical tests were two-tailed, and a p-value < 0.05 was considered statistically significant.

### 2.8 Ethical approval

Ethical approval was obtained from the Health Research Ethics Committee of the University of Benin Teaching Hospital, Benin City, Nigeria (Approval No. NHREC-UBTH-HREC/24/12/2022B), see Appendix A. Written informed consent was obtained from all participants before enrolment, and the study was conducted in accordance with the principles of the Declaration of Helsinki.

## 3. Results

### 3.1 Participant characteristics

A total of 14 participants were included in the biochemical component of the study, comprising seven patients with histologically confirmed primary lung cancer and seven apparently healthy controls. The median age of the lung cancer patients was 62 years, and females constituted a slight majority (57.1%) of the cohort. Most patients resided in urban areas (71.4%), while 28.6% lived in rural communities. Tobacco smoking was reported by 28.6% of patients, whereas 57.1% reported exposure to indoor air pollutants, primarily from biomass fuel combustion, and an equal proportion reported occupational or environmental exposure to outdoor air pollutants. Alcohol consumption and a family history of cancer were each reported by 28.6% of participants. The demographic and exposure characteristics of the lung cancer patients are summarised in **Table 1**.

**Table 1.**

| **Variable** | **Frequency** | **Percentage (%)** |
|---|---|---|
| Age (median) |  | 62 years |
| Sex |  |  |
| ⍰ Male | 3 | 43 |
| ⍰ Female | 4 | 57 |
| Highest level of education |  |  |
| ⍰ Primary | 4 | 57 |
| ⍰ Secondary | 0 | 0 |
| ⍰ Tertiary | 3 | 43 |
| Residential area |  |  |
| ⍰ Urban | 5 | 71 |
| ⍰ Rural | 2 | 29 |
| Smoked Tobacco | 2 | 29 |
| Exposure to indoor air pollutants* |  |  |
| ⍰ Cooking (Solid fuel, sawdust, animal dung) | 4 | 57 |
| ⍰ Poultry | 1 | 13 |
| Exposure to outdoor air pollutants (OAP)* | 4 | 57 |
| Consumed alcohol | 2 | 29 |
| Has a family history of cancer | 2 | 29 |

### 3.2 Inflammatory biomarkers

Plasma inflammatory biomarkers were consistently elevated among lung cancer patients compared with healthy controls (**Figure 2**). CRP concentrations were significantly higher (p < 0.05) in cases than controls. Similarly, IL-6 levels were approximately six-fold higher in patients with lung cancer (*p* < 0.01). IL-8 also demonstrated marked elevation in cases compared with controls (*p* = 0.01). Likewise, plasma TNF-*α* concentrations were substantially increased among patients *(p* = 0.01).

**Figure 1:**
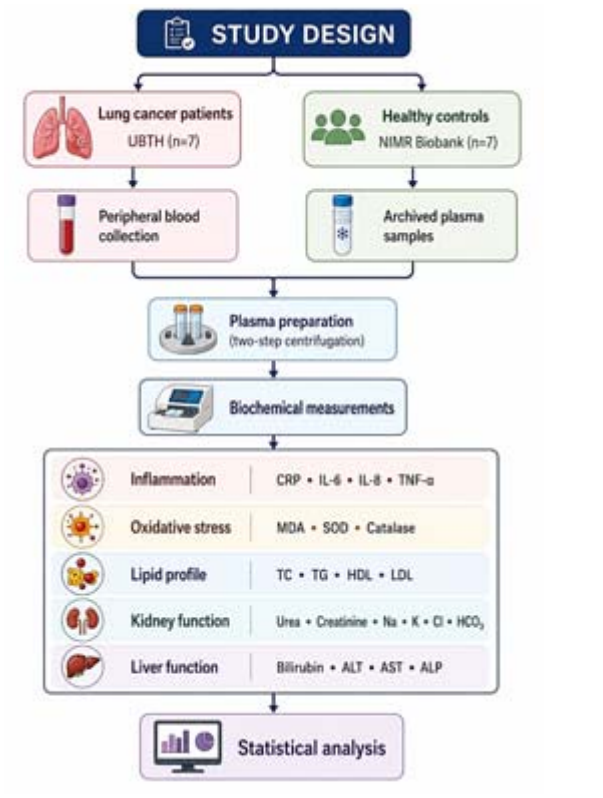
Study Design.

**Figure 2:**
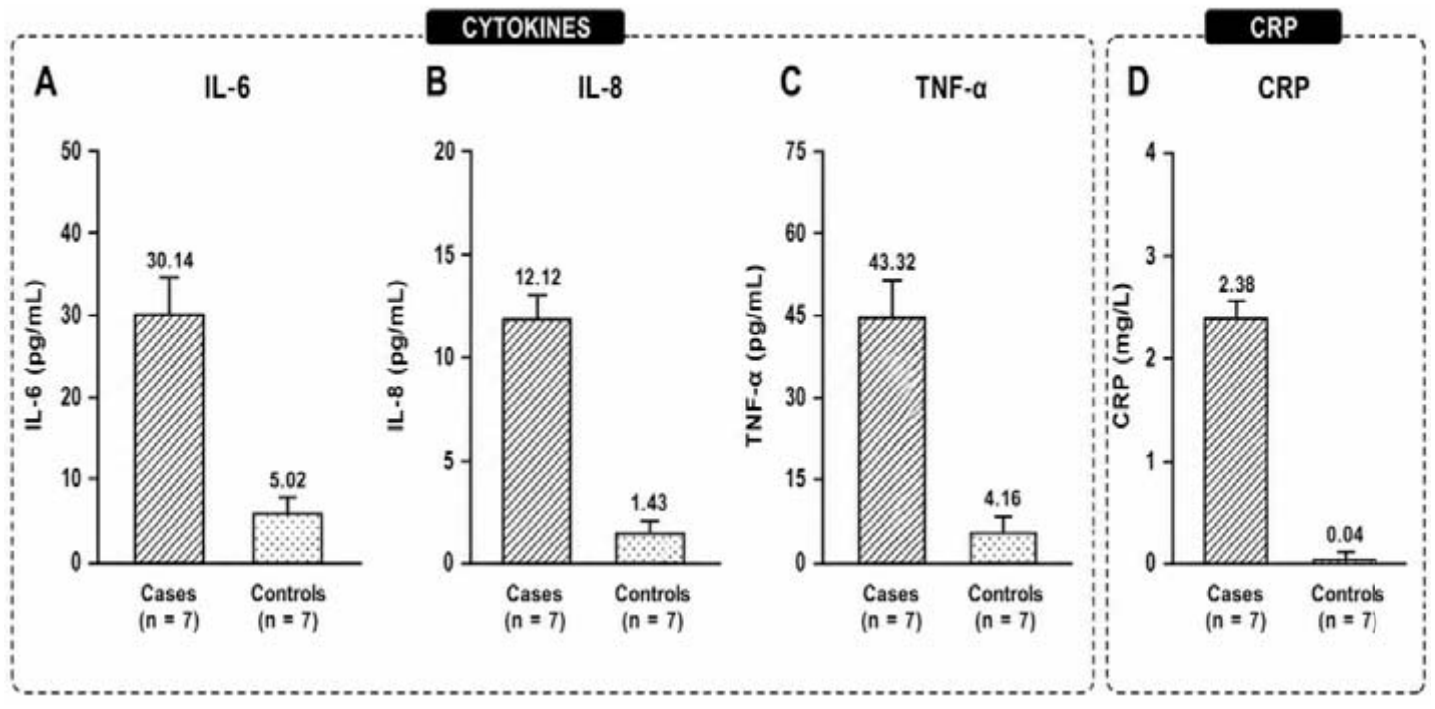
Comparison of inflammatory biomarkers: Inflammatory Cytokines: IL-6, IL-8, TNF-*α* and CRP between cases and controls.

### 3.3 Oxidative stress biomarkers

Significant alterations in oxidative stress biomarkers were observed between lung cancer patients and controls (**Figure 3**). Markers of lipid peroxidation were markedly elevated in cases, with mean plasma MDA concentrations increasing more than four-fold relative to controls. Conversely, antioxidant enzyme activities were substantially reduced in patients. SOD percent inhibition was significantly lower (p < 0.05) in cases compared to the control groups, and catalase activity was reduced by approximately two-folds in the cases.

**Figure 3:**
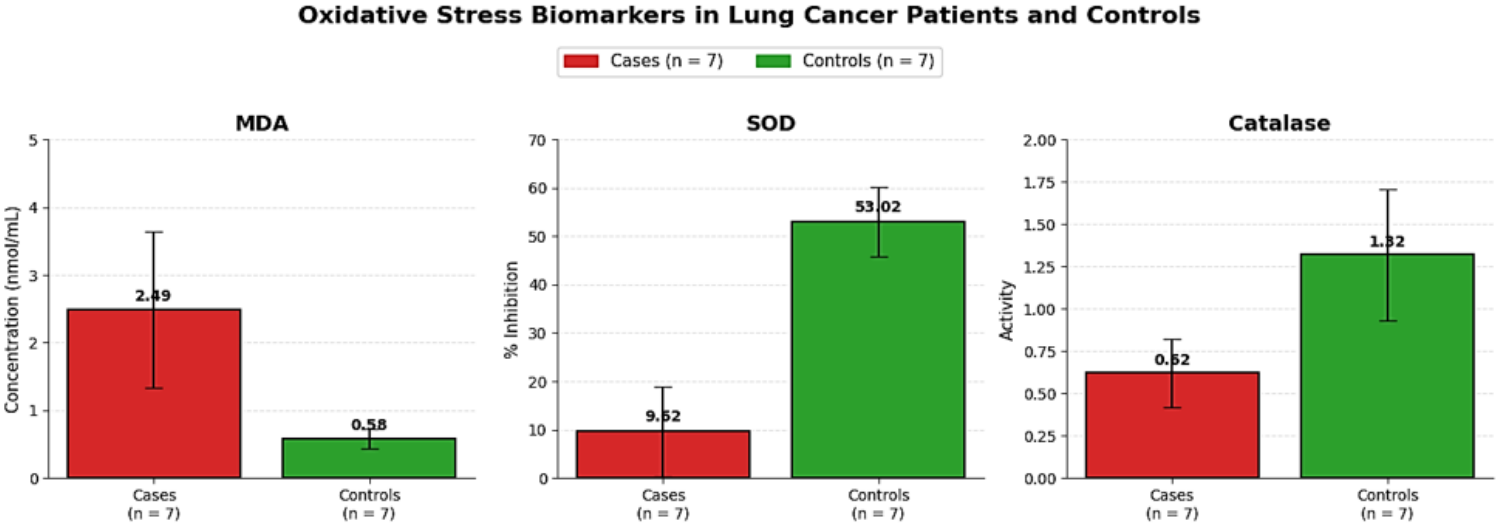
Comparison of MDA SOD and catalase levels between cases and controls

### 3.4 Lipid profile

Marked disturbances in lipid metabolism were observed among lung cancer patients (**Figure 4**). Total cholesterol concentrations were significantly lower in cases than controls (78.12 ± 3.14 vs. 132.48 ± 8.03 mg/dL; *p* = 0.0079). Similarly, HDL cholesterol was markedly reduced (24.28 ± 1.29 vs. 76.52 ± 5.68 mg/dL; *p* = 0.0117), while LDL cholesterol was also significantly lower in patients (16.19 ± 2.70 vs. 41.77 ± 2.48 mg/dL; *p* = 0.0119). In contrast, triglyceride concentrations were significantly elevated among lung cancer patients compared with controls (188.26 ± 3.30 vs. 70.99 ± 2.41 mg/dL; *p* = 0.0104).

**Figure 4:**
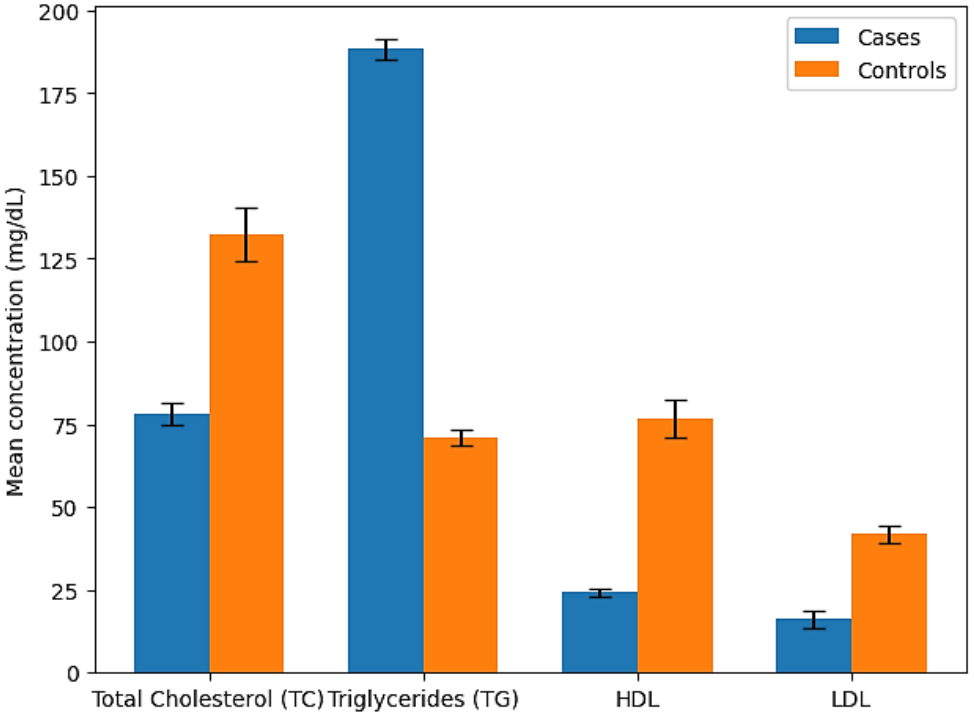
Comparison of lipid profile parameters between cases and controls.

### 3.5 Kidney function biomarkers

Significant differences in renal biochemical parameters were identified between lung cancer patients and controls (**Figure 5**). Patients exhibited significantly higher plasma urea (53.68 ± 4.34 vs. 17.07 ± 0.01 mg/dL; *p* = 0.0112) and creatinine concentrations (152.63 ± 18.52 vs. 98.41 ± 19.93 μmol/L; *p* = 0.0079), suggesting impaired renal function. Electrolyte analysis revealed significantly reduced chloride (57.80 ± 0.55 vs. 68.76 ± 1.12 mmol/L; *p* < 0.01), bicarbonate (17.90 ± 1.12 vs. 23.74 ± 1.65 mmol/L; *p* = 0.0107), potassium (3.08 ± 0.63 vs. 4.85 ± 0.45 mmol/L; *p* = 0.0119), and sodium concentrations (101.71 ± 7.98 vs. 134.95 ± 3.71 mmol/L; *p* < 0.01) in cases relative to controls.

**Figure 5:**
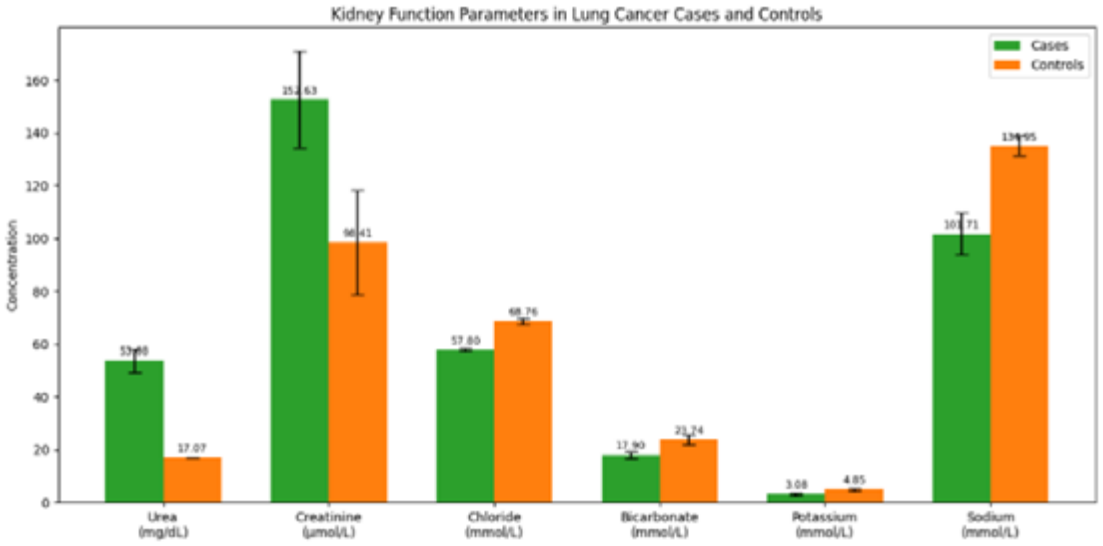
Comparison of kidney function parameters between cases and controls

### 3.6 Liver function biomarkers

Liver function parameters also differed significantly between lung cancer patients and controls (**Figure 6**). Total bilirubin concentrations were significantly lower among patients than controls (6.09 ± 0.25 vs. 14.59 ± 0.03 μmol/L; *p* = 0.0097). In contrast, liver enzyme activities were consistently elevated in the lung cancer group. ALT increased from 41.79 ± 4.81 U/L in controls to 88.88 ± 4.74 U/L in cases (*p* = 0.0086), AST increased from 7.81 ± 0.10 to 70.34 ± 1.35 U/L (*p* = 0.0097), and ALP increased from 200.48 ± 11.68 to 285.79 ± 4.77 U/L (*p* = 0.0086).

**Figure 6:**
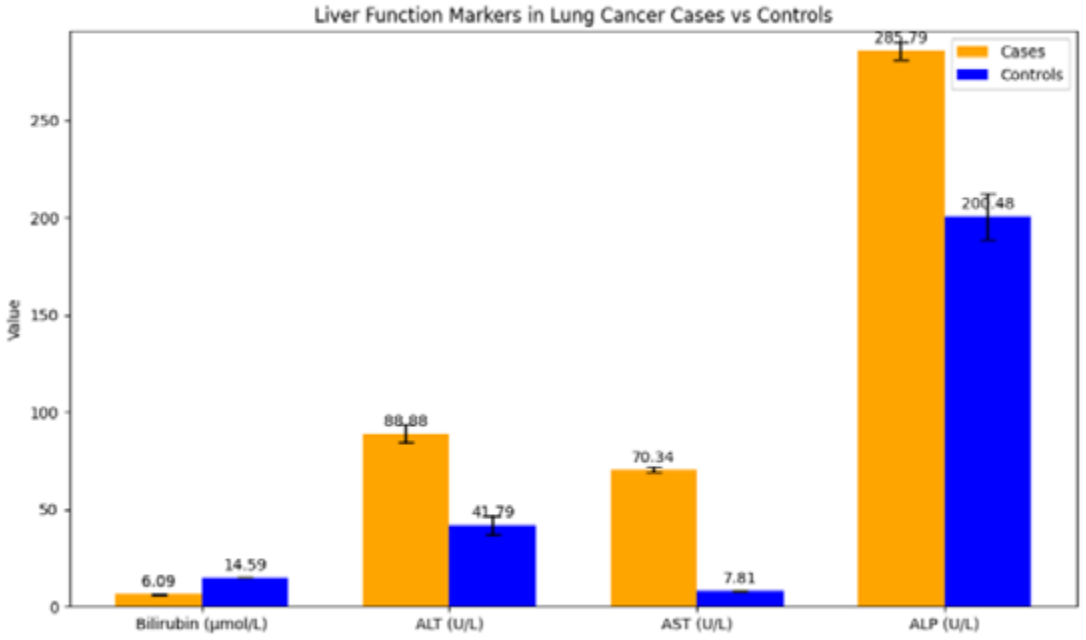
Comparison of liver function parameters between cases and controls.

## 4. Discussion

This pilot case-control study investigated systemic biochemical alterations associated with primary lung cancer in a Nigerian cohort by simultaneously evaluating inflammatory, oxidative stress, lipid, renal, and hepatic biomarkers. In all, lung cancer patients exhibited a coordinated pattern of biochemical dysregulation characterised by elevated inflammatory mediators (CRP, IL-6, IL-8, and TNF-*α*), increased oxidative stress, impaired antioxidant defence, dyslipidaemia, altered renal function, electrolyte imbalance, and hepatic dysfunction. These findings reinforce the concept that lung cancer is a systemic disease accompanied by widespread metabolic and physiological disturbances rather than a malignancy confined to the lungs. To our knowledge, this is among the first studies from Nigeria to comprehensively assess these interconnected biochemical pathways in patients with histologically confirmed lung cancer.

A major finding of this study was the significant elevation of circulating CRP, IL-6, IL-8, and TNF-*α* in lung cancer patients compared with controls. Chronic inflammation is now recognised as one of the hallmarks of cancer and contributes to tumour initiation, progression, angiogenesis, and immune evasion (Jomova et al., 2026). IL-6 promotes tumour growth through activation of the JAK/STAT3 signalling pathway, while IL-8 enhances angiogenesis and metastatic potential, and TNF-*α* amplifies inflammatory signalling through activation of *NF-κB* (Thuya et al., 2025; Meier & Brieger, 2025). Elevated CRP, an acute-phase protein synthesized in response to IL-6, further reflects the systemic inflammatory burden associated with malignancy. The simultaneous increase in all four biomarkers observed in this study is consistent with previous reports in lung cancer patients and supports the role of persistent inflammation in disease progression (Nishida & Andoh, 2025; Stares et al., 2024).

Oxidative stress was also markedly altered among lung cancer patients, as demonstrated by significantly increased MDA concentrations together with reduced SOD and catalase activities. Excessive production of reactive oxygen species is a well-established feature of cancer and contributes to DNA damage, lipid peroxidation, genomic instability, and tumour progression as evident from previous studies (Martinez-Outschoorn et al., 2017; Zabłocka-Słowińska et al., 2019). MDA, a major product of lipid peroxidation, is widely used as an indicator of oxidative damage and has been reported to be elevated in several studies of lung cancer (Gönenç et al., 2001; Cobanoglu et al., 2011). The accompanying reduction in SOD and catalase activities suggests depletion of endogenous antioxidant defence mechanisms, thereby permitting sustained oxidative injury. These findings highlight the close relationship between chronic inflammation and oxidative stress, two biological processes that reinforce one another during tumour development.

The present study further demonstrated significant disturbances in lipid metabolism, with lower concentrations of total cholesterol, HDL cholesterol, and LDL cholesterol, alongside markedly elevated triglyceride levels in lung cancer patients. Similar lipid alterations have been reported in previous clinical and epidemiological studies and are thought to reflect the metabolic reprogramming that accompanies malignant transformation (Kucharska-Newton et al., 2008; Lin et al., 2017). Rapidly proliferating tumour cells require substantial quantities of lipids for membrane synthesis, energy production, and intracellular signalling, resulting in increased lipid utilization and altered circulating lipid concentrations (Santos and Schulze 2012). In addition, systemic inflammation and cancer-associated cachexia may further contribute to these metabolic changes. The dyslipidaemic profile observed in this study therefore likely reflects both increased tumour metabolic demands and systemic metabolic adaptation to malignancy.

Apart from the observed inflammatory and metabolic alterations, lung cancer patients demonstrated evidence of renal dysfunction, including significantly elevated urea and creatinine concentrations together with reduced sodium, potassium, chloride, and bicarbonate levels. Although these abnormalities are not specific to lung cancer, they may arise from systemic inflammation, increased protein catabolism, altered fluid and electrolyte homeostasis, or paraneoplastic processes associated with advanced malignancy (Kadatane et al., 2023). Hyponatraemia, in particular, is a well-recognized complication in lung cancer and has been associated with adverse clinical outcomes (Li et al., 2024; Bao et al., 2026). The concurrent elevation of renal biomarkers and electrolyte disturbances observed in the present study suggests that lung cancer may exert systemic effects extending beyond the primary tumour, with potential implications for patient management and treatment tolerance.

Lung cancer patients exhibited increased ALT, AST, and ALP activities, whereas bilirubin concentrations were significantly reduced compared with controls. Elevated liver enzymes may reflect hepatocellular stress induced by systemic inflammation, oxidative injury, or altered hepatic metabolism rather than direct hepatic involvement by tumour (Dong & Li, 2026; Christakoudi et al., 2024). Conversely, bilirubin possesses endogenous antioxidant properties, and lower circulating concentrations have been associated with increased oxidative stress and susceptibility to chronic diseases, including certain cancers (Gargalionis et al., 2026; Shin et al., 2025). These hepatic biochemical changes, together with the inflammatory and oxidative stress findings further suggest widespread metabolic dysregulation findings that may be attributable to lung cancer.

The biochemical alterations identified in this study suggest the presence of an integrated systemic signature of lung cancer. Elevated inflammatory cytokines occurred concurrently with increased oxidative stress, impaired antioxidant defence, dyslipidaemia, renal dysfunction, electrolyte imbalance, and altered hepatic biomarkers, indicating that these pathways are biologically interconnected rather than independent phenomena. This integrated perspective may provide greater insight into the systemic consequences of lung cancer than evaluation of individual biomarkers alone and supports the rationale for investigating multi-marker panels in future studies.

This study represents one of the first reports from Nigeria to simultaneously investigate inflammatory, oxidative stress, lipid, renal, and hepatic biomarkers in histologically confirmed lung cancer patients. The integrated assessment of multiple biochemical pathways provides a more comprehensive understanding of the systemic effects of lung cancer within an African population.

### Study Limitations

The study was conducted as a single-centre pilot investigation with a relatively small sample size, and archived plasma samples were used as controls. Furthermore, the cross-sectional design precludes causal inference, and biomarker changes could not be evaluated according to disease stage or treatment status. Based on these, larger multi-centre prospective studies are required to validate these findings and determine their diagnostic and prognostic utility.

## 5. Conclusions

In conclusion, primary lung cancer was associated with coordinated disturbances in inflammatory, oxidative, metabolic, renal, and hepatic biomarkers among Nigerian patients. These findings highlight the systemic nature of lung cancer and suggest that integrated biochemical profiling may complement existing approaches for understanding disease biology and monitoring patients. Future studies involving larger and more diverse cohorts are warranted to validate these preliminary observations and explore the clinical utility of combined biomarker panels in lung cancer.

## Data Availability

All data produced in the present work are contained in the manuscript

## 6. Patents

Not Applicable

## Supplementary Materials

There are no supplementary materials.

## Author Contributions

BE, OK, AE, EO, SA, CE, KO

Conceptualization, B.E., O.K., S.A.; methodology, B.E., O.K., S.A.; formal analysis, B.E., O.K., S.A.; investigation, B.E., O.K., S.A.; resources, K.O., A.E., E.O., C.E.; data curation, B.E., O.K.; writing—original draft preparation, B.E., O.K., S.A., K.O.; writing—review and editing, B.E., O.K., S.A., K.O.; visualization, B.E.; supervision, K.O., O.K., S.A.; project administration, K.O.; funding acquisition, B.E. All authors have read and agreed to the published version of the manuscript.

## Funding

This research received no external funding

## Institutional Review Board Statement

The study was conducted in accordance with the Declaration of Helsinki, and approved by the Health Research Ethics Committee of the University of Benin Teaching Hospital, Benin City, Nigeria (Approval No. NHREC-UBTH-HREC/24/12/2022B).

## Informed Consent Statement

Informed consent was obtained from all subjects involved in the study.

## Data Availability Statement

All data are included in the manuscript.

## Acknowledgments

We acknowledge the support given by the technical staff of the Department of Biochemistry, Mountain Top University while carrying out the calorimetric assays of this study. During the preparation of this manuscript, the author(s) used ChatGPT for the purposes of creating Figure 1, The figure representing the study design.

## Conflicts of Interest

The authors declare no conflicts of interest.

## Abbreviations

The following abbreviations are used in this manuscript:

LC: Lung Cancer
ELISA: Enzyme-Linked Immunosorbent Assay

## Appendix A ETHICAL APPROVAL – UBTH

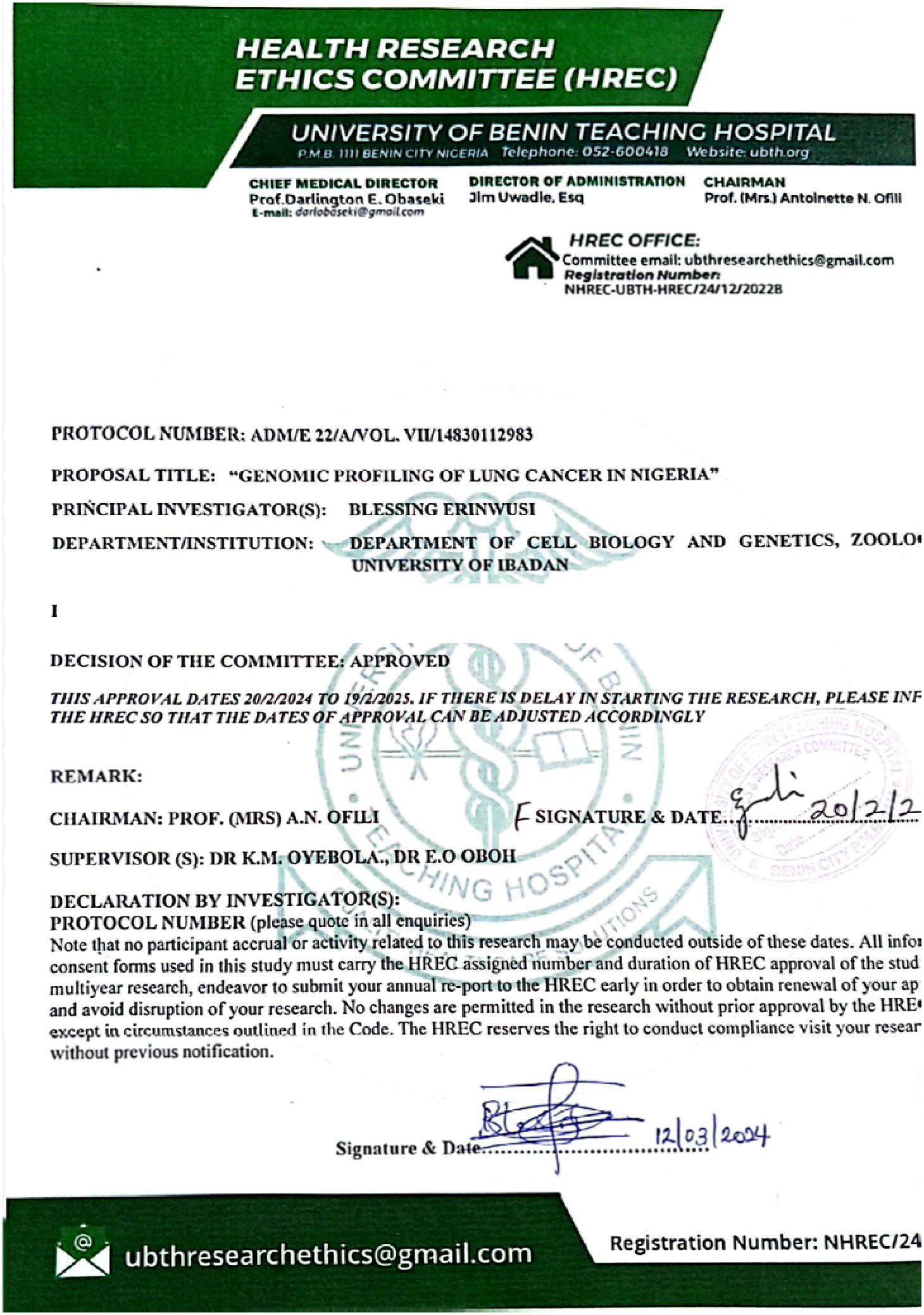

## Notes

### Competing Interest Statement

The authors have declared no competing interest.

